# Mapping stillbirth risk across local authorities in England by integrating multiple national data sources

**DOI:** 10.64898/2026.11.26.26369042

**Authors:** Emanuele Giorgi, Ranveer Basra, Alexander E. P. Heazell

## Abstract

**Background:** Stillbirth rates in England remain above the national ambition and vary substantially between local areas. However, stillbirth is a relatively rare outcome, making local rates difficult to estimate precisely, and published data on maternal risk factors are released at different geographies and are often incomplete.

**Objectives:** To estimate stillbirth risk for every local authority district (LAD) in England, to assess the predictive power of LAD-level characteristics for this risk, and to identify LADs with a high probability of elevated risk.

**Methods:** Ecological small-area study of 294 LADs in England in 2024, using national birth registration, Census, deprivation and maternity data. Stillbirth counts were analysed with a Poisson generalised linear mixed model including six pre-specified covariates: deprivation, the Black and South Asian population shares, deliveries to mothers aged 35 or over, smoking at delivery and obesity in early pregnancy. Obesity in pregnancy, published only for upper-tier authorities and often missing, was estimated jointly as an unobserved LAD-level variable. The predictive contribution of the covariates was assessed by ten-fold cross-validation. High-risk districts were identified by the probability that their rate exceeded the England rate and thresholds 10% and 20% above it.

**Results:** There were 2,182 stillbirths among 569,890 total births (3.829 per 1,000). The covariates explained 82.1% of the residual variation between districts. The South Asian population share was most clearly associated with risk (rate ratio 1.047 per 5 percentage points, 95% credible interval 1.012, 1.084). Thirty-three districts had a probability above 0.8 of exceeding the England rate, and seven of exceeding it by 20%: Leicester, Sandwell, Birmingham, Barking and Dagenham, Luton, Newham and Wolverhampton.

**Conclusions:** Model-based approaches that integrate routinely published national data, including incomplete covariates, can identify districts with elevated stillbirth risk using exceedance probabilities of policy-relevant thresholds and help guide local prevention.

**Synopsis:** *Study Question:* How do we combine data from multiple national data sources to identify areas of elevated risk for stillbirths?

*What’s already known:* Stillbirth rates in England differ by ethnicity and deprivation and remain above the national ambition, but stillbirth is a relatively rare outcome and data on maternal risk factors are published at different geographies and are often incomplete.

*What this study adds:* Integrating national birth registration, Census, deprivation and maternity data in a model that handles incomplete covariates, we estimated stillbirth risk for all 294 districts. Area characteristics explained most of the variation between districts, and exceedance probabilities identified seven districts very likely to have rates at least 20% above the England rate.

## Background

Stillbirth remains a major public health concern in England. In 2024 there were 2,182 stillbirths, a rate of 3.8 per 1,000 total births^1^, still well above the national ambition, set for 2025, of halving the 2010 rate, equivalent to about 2.6 per 1,000^2^. Stillbirth rates differ markedly by maternal ethnicity and socioeconomic deprivation^3–5^, and established risk factors include older maternal age, smoking and obesity^6^. Because these characteristics are unevenly distributed across the country, stillbirth risk is also likely to vary between local areas, and local authorities and maternity services need reliable local estimates to decide where public health strategies directed at stillbirth prevention should be prioritised.

Producing such estimates is difficult. Stillbirths are rare, so most local areas record only a small number each year, and crude rates fluctuate widely from one year to the next, making them a poor guide to the underlying risk^7^. At the same time, a wealth of routinely published national data describes the demographic, socioeconomic and maternal characteristics of local populations. These data are freely available but are released by different organisations, refer to different periods and geographical units, and are often incomplete, which makes them difficult to combine. To our knowledge, no previous study has integrated these sources to map stillbirth risk and to understand its variation across local areas in England.

In this study we combined these national data sources in a model-based approach to estimate stillbirth risk for every local authority district in England in 2024. We aimed to describe how much area characteristics contribute to predicting stillbirth risk, and to identify the districts with a high probability of elevated risk.

## Methods

### Data

We conducted an ecological study of stillbirth in England in 2024, with the local authority district (LAD) as the unit of analysis. We used the 296 LADs defined in May 2024^8^, combining the Isles of Scilly with Cornwall and the City of London with Hackney since the data sources used in this analysis publish these pairs jointly, which gave 294 analysis units. Each LAD was assigned to one of the nine English regions, as listed in the ONS birth registration tables^1^. The study used only publicly available aggregate statistics, so ethical approval was not required.

Counts of live births and stillbirths by the mother’s usual area of residence were taken from the ONS birth registration statistics for 2024^1^. Registration of births and stillbirths is a legal requirement, so these counts are effectively complete^9^. A stillbirth is a baby born after 24 or more completed weeks of pregnancy that did not breathe or show any other signs of life^10^, and, following ONS and MBRRACE-UK practice, we expressed rates per 1,000 total births (live births plus stillbirths)^3,11^.

Six covariates were chosen from established risk factors for stillbirth in high-income countries^3–6^. Deprivation was measured by the Index of Multiple Deprivation 2025, which combines seven domains of deprivation for each of the 33,755 Lower layer Super Output Areas (LSOAs) in England^12,13^; we converted LSOA ranks to national percentiles (100 = most deprived) and averaged them within each LAD. The percentages of residents of Black and of South Asian ethnicity were taken from table TS022 of the 2021 Census^14^. From the Fingertips public health profiles of the Office for Health Improvement and Disparities (OHID)^15^ we obtained, for 2024/25, the financial year closest to the births, the percentage of deliveries to women aged 35 or over, derived from Hospital Episode Statistics^16^, and the percentage of women known to smoke at the time of delivery, from the NHS Smoking at Time of Delivery collection^17^. We also obtained adult obesity prevalence (BMI ≥ 30 kg/m², self-reported) from the Active Lives Adult Survey^18^, which was used to help estimate obesity in pregnancy.

The sixth covariate, obesity in early pregnancy, is the percentage of women with a body mass index (BMI) of 30 kg/m^2^ or more at the antenatal booking appointment, derived from the Maternity Services Data Set^15,19^. It is published only for upper-tier local authorities and is withheld where recording of BMI is incomplete; values were available for 99 of the 151 upper-tier authorities containing our LADs in 2022/23, 2023/24 or both; to address the issue of missing data, we developed a joint modelling approach with stillbirth rates, detailed in the next section. Harmonisation of the data, definitions and maps of all covariates are given in Section S1 and Figure S1 of the Supplementary Material. The harmonised data are distributed with the R package *stillbirthmap* (https://github.com/giorgistat/stillbirths-mapping).

### Statistical modelling

We analysed the stillbirth counts with a Poisson generalised linear mixed model. Conditionally on a LAD-specific random effect *Z_i_*, the number of stillbirths in LAD *i*, *Y_i_*, was assumed to follow a Poisson distribution with mean *b_i_*λ*_i_*, where *b_i_* is the number of total births and λ*_i_* the underlying stillbirth rate per birth, with

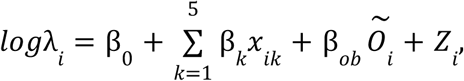

where *x_ik_* are the five covariates observed for every LAD, *Õ_i_* is the standardised percentage of women with obesity in early pregnancy, and the *Z_i_* are independent normal random effects with mean zero and standard deviation σ. The random effect captures variation between LADs not explained by the covariates and allows for overdispersion relative to the Poisson distribution. It also produces the smoothing that stabilises estimates for small areas: each LAD’s estimated rate combines its own data with the rate predicted from its covariates, giving more weight to its own data the larger its expected number of stillbirths^7^. All six covariates were kept in the model regardless of the strength of their estimated associations, because they were chosen in advance on substantive grounds. Covariates were standardised, and associations are reported as rate ratios (RRs) for practically meaningful increments: 10 percentile points of deprivation, 5 percentage points (pp) for ethnicity, maternal age and obesity, and 2 pp for smoking.

Because obesity in early pregnancy is published only for upper-tier authorities and is missing for about a third of them, we treated each LAD’s percentage, *O_i_*, as an unobserved variable estimated jointly with the stillbirth model. In one component, *O_i_* depends linearly on the LAD’s adult obesity, maternal age, deprivation, ethnicity and smoking, with a random effect shared by LADs in the same upper-tier authority. In a second component, each published value is treated as a measurement, with binomial sampling error and additional recording error, of the births-weighted average of *O_i_* over the LADs in that authority, with a separate shift for 2022/23. The latent *O_i_*, standardised as *Õ_i_* = (*O_i_* − *c*)/*s* with *c* and *s* the mean and standard deviation of the published values, enters the stillbirth model. Fitting all components together propagates the uncertainty about each LAD’s obesity level to the RRs, the estimated rates and the exceedance probabilities, and gives estimates for LADs whose upper-tier values are withheld. The full specification is given in Section S3.

The model was fitted in a Bayesian framework with weakly informative priors (normal with standard deviation 0.5 for the standardised log RRs and half-normal with scale 1 for σ)^20^, using Hamiltonian Monte Carlo implemented in Stan^21^ within the R^22^ software environment (four chains, 4,000 posterior draws). We tested the residuals for spatial correlation with Moran’s I^23^ (Section S4). The contribution of the covariates to predicting stillbirth was described by ten-fold cross-validation, scoring the predicted counts of withheld LADs with the logarithmic and ranked probability scores^24,25^, comparing the main model with a model without covariates and refitting it with each covariate removed in turn. The calibration of the cross-validated predictions was checked against replicate counts simulated from the model (Section S5). In sensitivity analyses we replaced obesity in pregnancy with adult obesity, used a wider prior for σ and excluded 50 LADs with data-quality flags (Section S6).

### Identification of high-risk areas

A map of estimated rates does not show how confident we can be that an area’s risk is genuinely high. For each LAD we therefore calculated the exceedance probability, the posterior probability that its underlying rate exceeds a given threshold, estimated as the proportion of posterior draws above the threshold. A probability close to 1 indicates strong evidence that the rate is above the threshold, a probability close to 0 strong evidence that it is below, and intermediate values indicate that the data cannot tell, which is typical of LADs with few births. Our main threshold was the England rate in 2024, rounded to 3.83 per 1,000 total births. Raising the threshold to 10% (4.21 per 1,000) and 20% (4.59 per 1,000) above the England rate retains only areas whose excess risk is estimated as high with relatively higher precision, so the successive maps identify the areas of greatest concern in sharper contrast with other LADs. We also report the national ambition of 2.6 per 1,000, half the 2010 rate^2^. LADs with an exceedance probability above 0.8 were classed as high-probability areas and those below 0.2 as low-probability areas^7^. Within each region, LADs were ranked by their probability of exceeding the stillbirth rate in England.

## Results

There were 567,708 live births and 2,182 stillbirths in the 294 LADs in 2024, an England rate of 3.829 per 1,000 total births (Table 1). LADs ranged from 257 to 15,643 births, half recorded five or fewer stillbirths, and crude rates ranged from 0.000 to 9.046 per 1,000. Counts varied between LADs more than expected if all shared the England rate (dispersion 1.195).

**Table 1.**
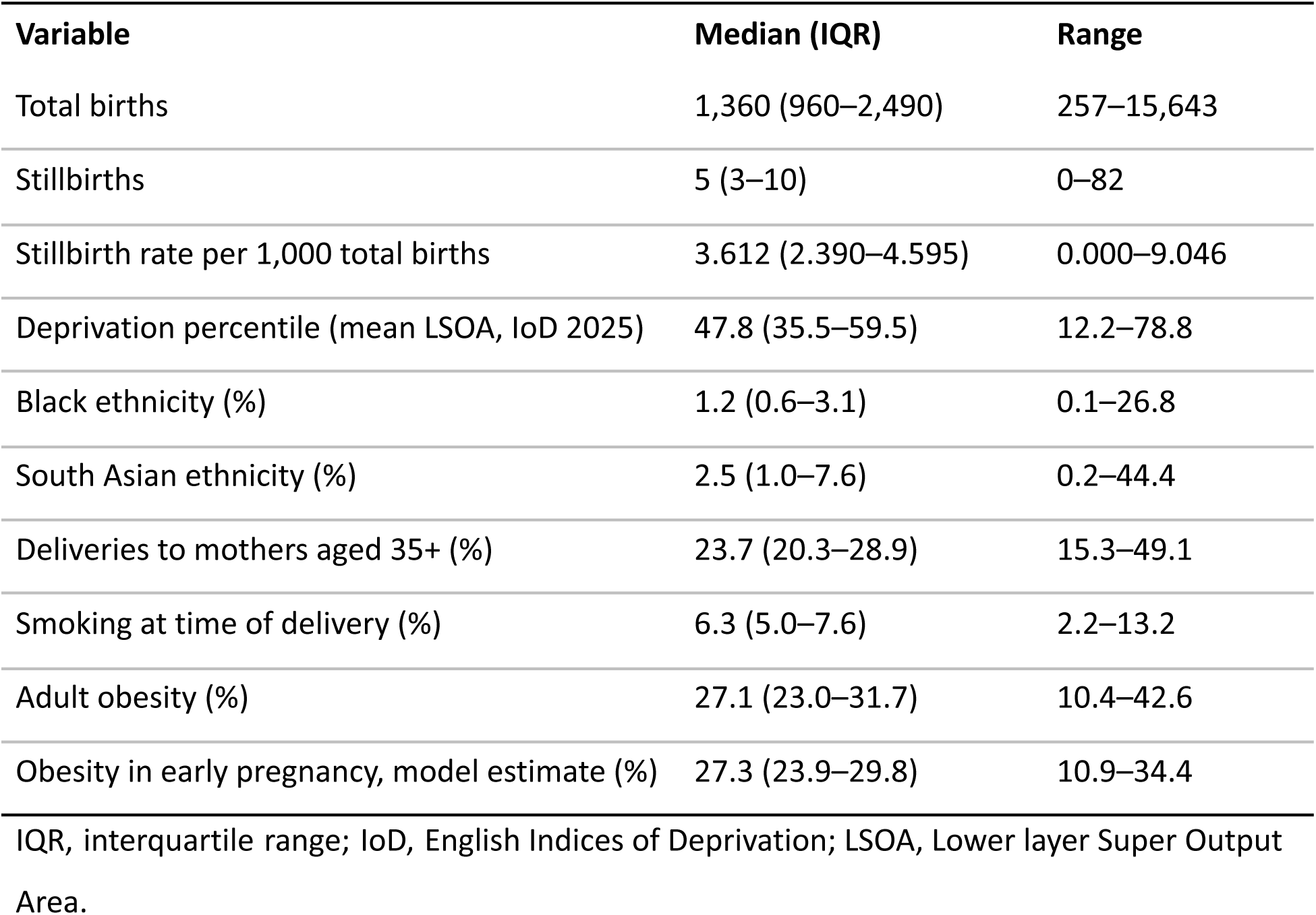
Characteristics of the 294 local authority districts, England 2024.

| **Variable** | **Median (IQR)** | **Range** |
|---|---|---|
| Total births | 1,360 (960–2,490) | 257–15,643 |
| Stillbirths | 5 (3–10) | 0–82 |
| Stillbirth rate per 1,000 total births | 3.612 (2.390–4.595) | 0.000–9.046 |
| Deprivation percentile (mean LSOA, IoD 2025) | 47.8 (35.5–59.5) | 12.2–78.8 |
| Black ethnicity (%) | 1.2 (0.6–3.1) | 0.1–26.8 |
| South Asian ethnicity (%) | 2.5 (1.0–7.6) | 0.2–44.4 |
| Deliveries to mothers aged 35+ (%) | 23.7 (20.3–28.9) | 15.3–49.1 |
| Smoking at time of delivery (%) | 6.3 (5.0–7.6) | 2.2–13.2 |
| Adult obesity (%) | 27.1 (23.0–31.7) | 10.4–42.6 |
| Obesity in early pregnancy, model estimate (%) | 27.3 (23.9–29.8) | 10.9–34.4 |

IQR, interquartile range; IoD, English Indices of Deprivation; LSOA, Lower layer Super Output Area.

Including the covariates reduced the standard deviation of the LAD random effects from 0.176 (95% credible interval [CrI] 0.095, 0.247) to 0.074 (95% CrI 0.004, 0.175), a reduction of 82.1% in their variance. All RRs were above 1, but only the South Asian population share had a credible interval excluding 1 (RR 1.047 per 5 pp, 95% CrI 1.012, 1.084) (Table 2). Obesity in early pregnancy had the largest point estimate (RR 1.119 per 5 pp, 95% CrI 0.939, 1.332). Deprivation alone was clearly associated with risk (RR 1.088 per 10 points, 95% CrI 1.053, 1.123), but less so after adjustment (RR 1.036, 95% CrI 0.985, 1.085), because deprivation, ethnicity and maternal characteristics are correlated across areas.

**Table 2.** Rate ratios (posterior median and 95% credible interval) for stillbirth, main model, England 2024.

| **Covariate** | **Increment** | **Rate ratio (95% CrI)** | **P(RR > 1)** |
|---|---|---|---|
| Deprivation (IoD 2025) | 10 percentile points | 1.036 (0.985, 1.085) | 0.922 |
| Black ethnicity | 5 pp | 1.041 (0.973, 1.115) | 0.887 |
| South Asian ethnicity | 5 pp | 1.047 (1.012, 1.084) | 0.995 |
| Deliveries to mothers aged 35+ | 5 pp | 1.036 (0.911, 1.183) | 0.697 |
| Smoking at time of delivery | 2 pp | 1.005 (0.931, 1.080) | 0.546 |
| Obesity in early pregnancy | 5 pp | 1.119 (0.939, 1.332) | 0.890 |

CrI, credible interval; pp, percentage points. All covariates are included simultaneously; obesity in early pregnancy is estimated jointly as an unobserved LAD-level variable.

In cross-validation the covariates improved the prediction of withheld LAD counts, mainly through deprivation and the South Asian population share, which carried the most information not provided by the other covariates; predictions were well calibrated, the residuals showed no spatial correlation, and the RRs were stable in sensitivity analyses (Sections S4, S5 and S6).

Estimated stillbirth rates ranged from 2.694 to 5.589 per 1,000 total births, with the highest rates in the West Midlands conurbation, Leicester, Luton, east and outer west London and the towns of Lancashire, Greater Manchester and West Yorkshire, and rates below the England average across most of southern and eastern England (Figure 1).

**Figure 1.**
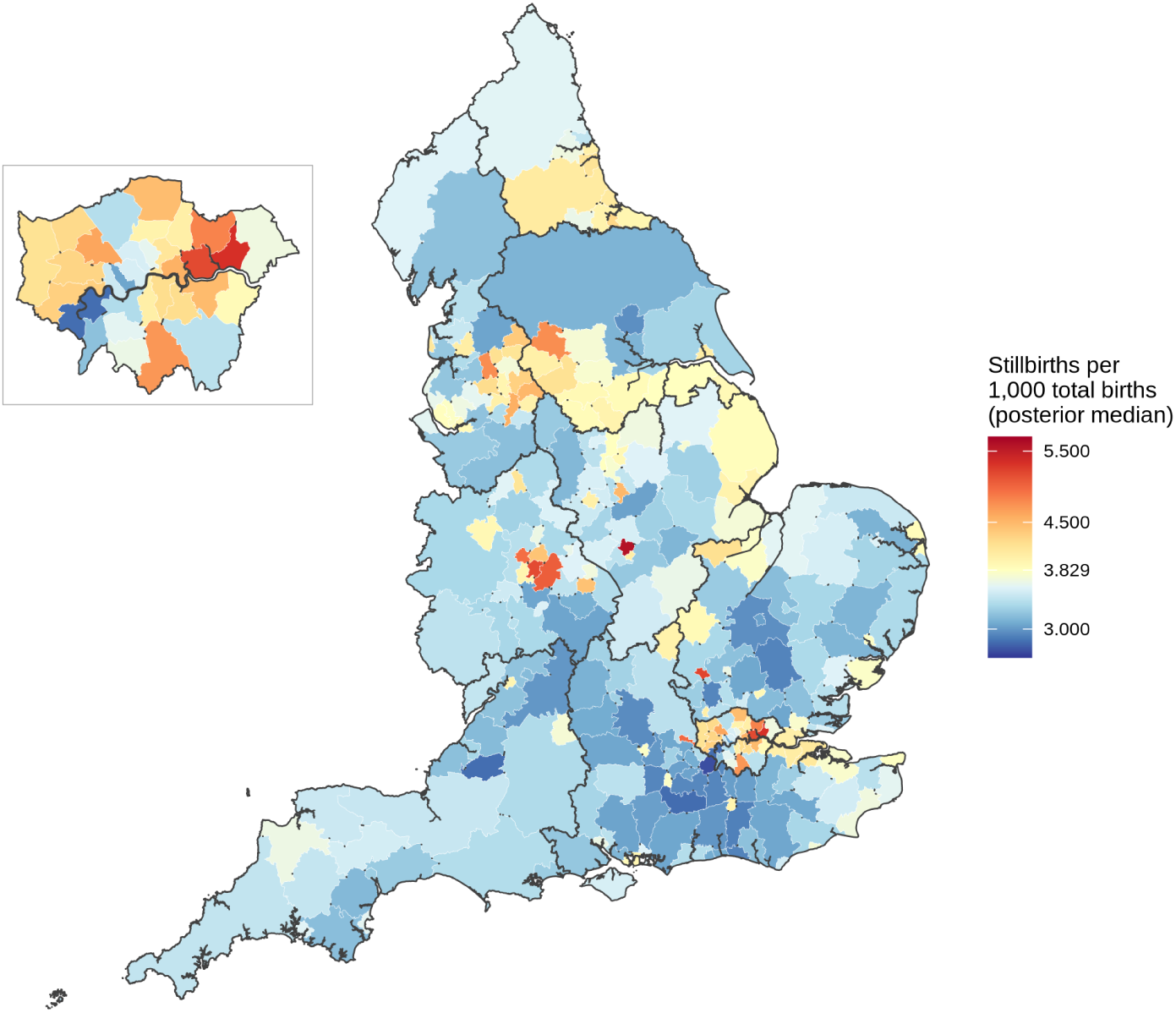
Model-estimated stillbirth rate per 1,000 total births (posterior median) by local authority district, England 2024. The colour scale is centred on the England rate (3.829 per 1,000); region boundaries are outlined and London is shown in the inset.

Thirty-three LADs had a probability above 0.8 of exceeding the England rate, and 154 a probability below 0.2 (Figure 2). Thirteen remained high-probability at 10% above the England rate and seven at 20% above: Leicester (probability 0.981), Sandwell (0.921), Birmingham (0.915), Barking and Dagenham (0.905), Luton (0.902), Newham (0.864) and Wolverhampton (0.829). Almost all LADs (291) had a probability above 0.8 of exceeding the national ambition.

**Figure 2.**
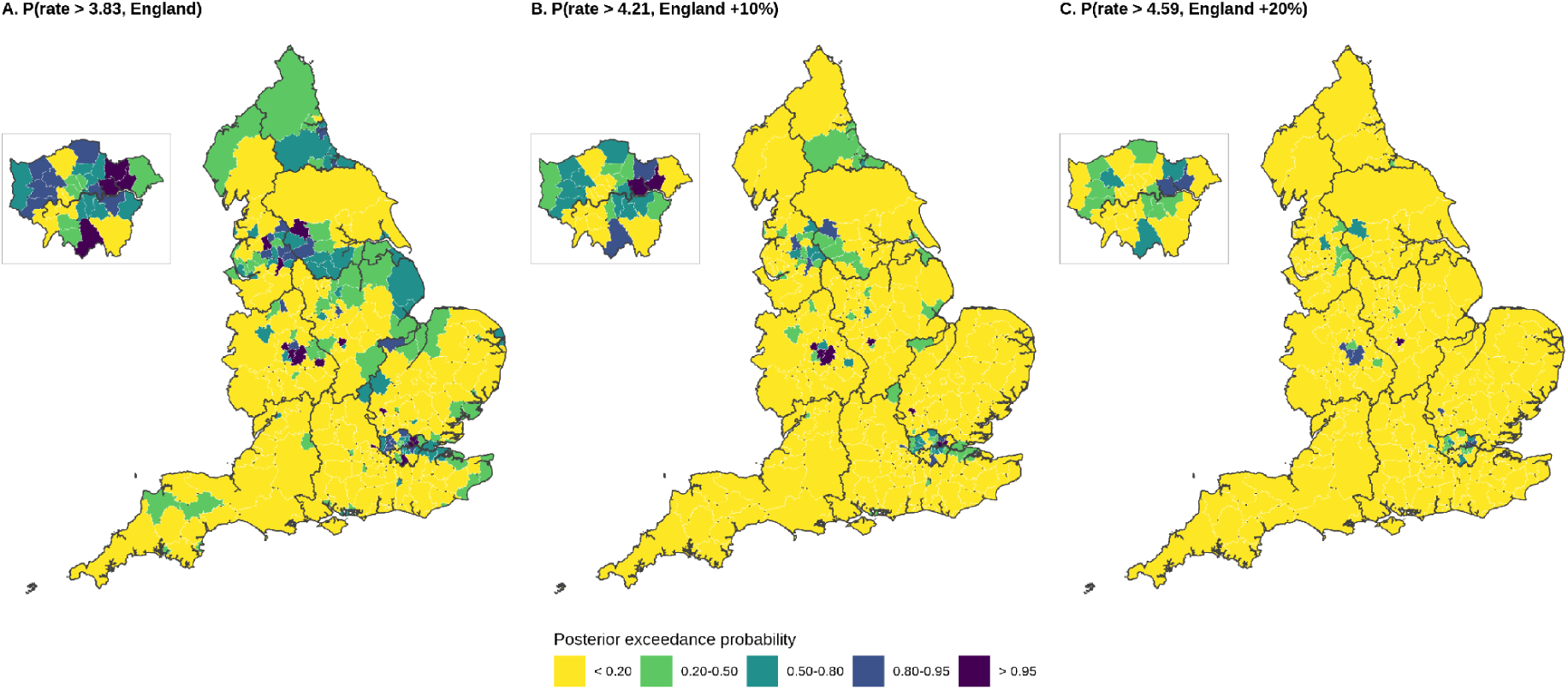
Posterior probability that the 2024 stillbirth rate exceeds the England rate (A), the England rate +10% (B) and the England rate +20% (C), by local authority district. Darker colours indicate stronger evidence of elevated risk; region boundaries are outlined and London is shown in the inset.

High-probability LADs were concentrated in London (11), the North West (7) and the West Midlands (6), with one or two in each other region and none in the South West (Table 3, Figure 3). The North East had the highest crude regional rate (4.356 per 1,000), but its excess was spread across many authorities, few of which reached the 0.8 threshold. Similarly, deprived coastal towns such as Hartlepool (0.747), Blackpool (0.707) and Hull (0.656) had probabilities between 0.6 and 0.8: their high crude rates rest on small numbers, and their covariates predict lower risk than those of ethnically diverse urban areas. The ranking of all LADs, with all posterior summaries, is given in the Supplementary Data.

**Figure 3.**
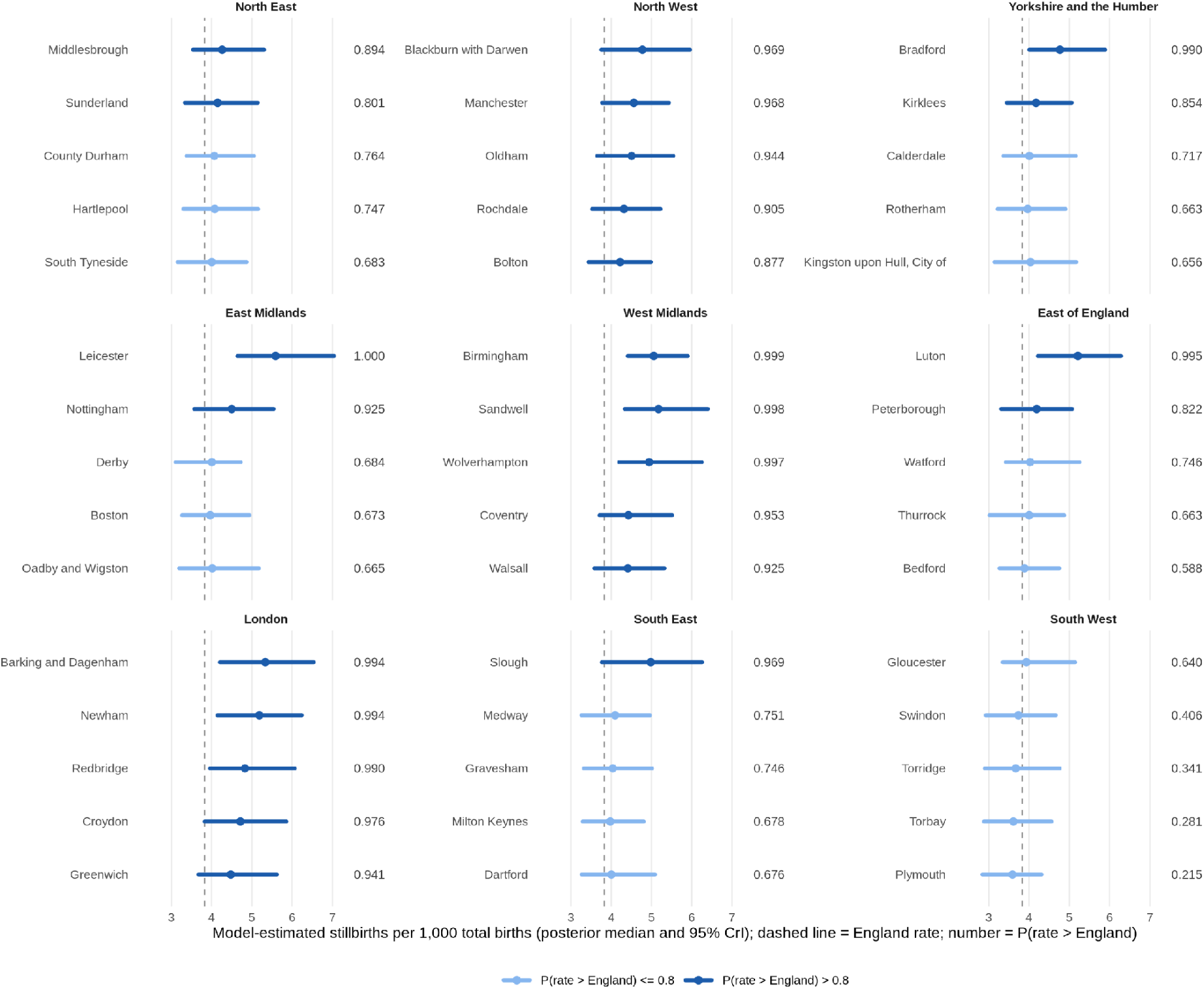
Model-estimated stillbirth rate (posterior median and 95% credible interval) for the five LADs in each region with the highest probability of exceeding the England rate, ordered by that probability (shown on the right). Dark blue indicates a probability above 0.8; the dashed line marks the England rate (3.829 per 1,000 total births).

**Table 3.**
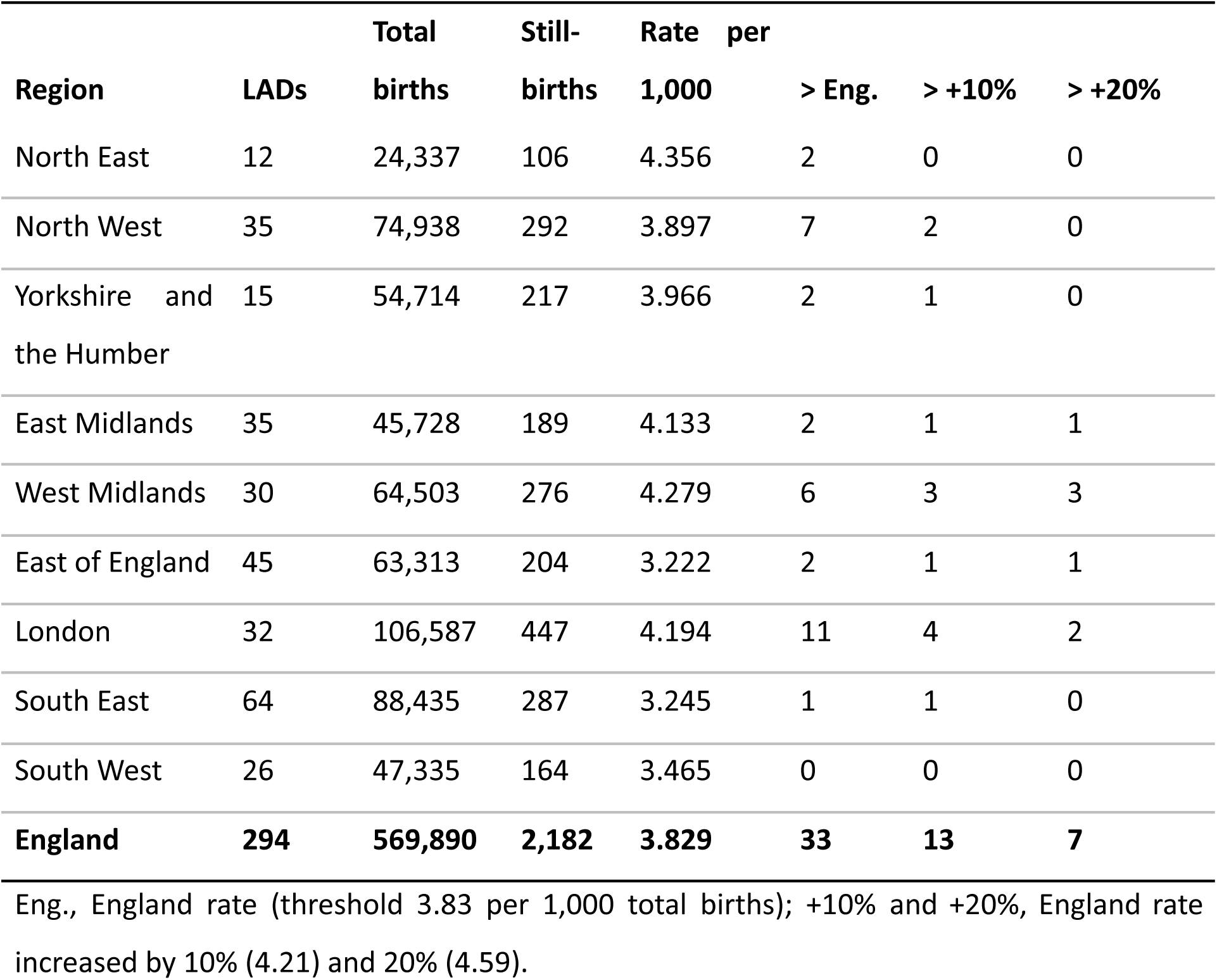
Stillbirths by region and number of LADs with a high probability (above 0.8) of exceeding each threshold, England 2024.

### Comment

#### Principal findings

Using routinely published national data, we estimated stillbirth risk for every local authority district in England and found that population characteristics explained most of the variation between districts. The South Asian population share was the characteristic most clearly associated with risk. Deprivation, when included as the only covariate, captured most of the improvement in prediction, but in the joint model its information was largely shared with the other covariates. The South Asian share was the only covariate whose removal from the joint model noticeably reduced predictive performance. Exceedance probabilities consistently identified Leicester, Sandwell, Birmingham, Barking and Dagenham, Luton, Newham and Wolverhampton as districts with a high probability of rates at least 20% above the England rate. In 291 of the 294 districts the probability of exceeding the national ambition of 2.6 per 1,000 was above 0.8, and in none was below 0.6, indicating that the gap to the target is not confined to a few high-risk areas.

#### Strengths of the study

This study relies entirely on publicly available national data, and the analysis is implemented in openly available code, so the estimates can be updated routinely as new birth registrations and indicators are released. Exceedance probabilities quantify the uncertainty in each district’s estimate and identify high-risk areas on the strength of the evidence rather than on point estimates alone, which avoids flagging districts whose high crude rates rest on small numbers of stillbirths. Finally, the joint modelling approach allowed us to include obesity in early pregnancy despite its being published at a coarser geography and only incompletely, while carrying the uncertainty from the missing values through to the estimated risks.

#### Limitations of the data

This study has several limitations. As an ecological analysis, its associations describe districts rather than individual women and birthing people and as such are open to ecological bias. Several indicators measure their target imperfectly. Ethnicity refers to the whole resident population rather than to women giving birth, smoking at delivery is reported for commissioning areas that contain several districts, and the indicators refer to different periods, from the 2021 Census to the 2024/25 financial year. Obesity in early pregnancy was withheld for authorities with incomplete recording of BMI; if obesity levels in these authorities differ from what their characteristics predict, their estimates, and the associations that depend on them, may be biased. The latent model for obesity in early pregnancy also assumes that differences between districts within an upper-tier authority are explained by their covariates. Because the analysis used a single year of births, many districts had too few stillbirths for their risk to be classified: at the England threshold, 107 of the 294 districts had exceedance probabilities between 0.2 and 0.8. District size may also affect how the results can be used. A large district may cover diverse communities and be served by several maternity units, so a high exceedance probability may signal a problem without indicating where within the district it lies. In a small district, the affected communities and services may be easier to identify, which could make an elevated estimate more directly actionable. Analysing data at a finer spatial resolution, where available, may help to locate more precisely where within a district risk is concentrated.

#### Interpretation

Our model was designed to describe and predict the geographical variation in stillbirth risk, not to estimate causal effects. The rate ratios should therefore be read as measures of association between district characteristics and district stillbirth rates, adjusted for the other covariates. They do not quantify the effect that changing any one characteristic would have on stillbirth. With this caveat, the associations are consistent with what is known at the individual level. The higher risk in districts with larger South Asian populations agrees with the elevated stillbirth rates among women of South Asian ethnicity reported in national surveillance and cohort studies^3,5^. The attenuation of the association with deprivation after adjustment reflects the extent to which deprivation, ethnicity and maternal characteristics coincide geographically, and is consistent with evidence that ethnic and socioeconomic inequalities in stillbirth overlap^4^. The positive but imprecise association with obesity in early pregnancy is in the expected direction^6^, and its imprecision reflects how incompletely this indicator is published.

Stillbirth and perinatal death in high-income countries are increasingly recognised as sentinel indicators of population health and social equity^26^. Although substantial reductions in perinatal mortality have been achieved over recent decades in the UK, progress in reducing stillbirth has slowed since 2020, and the government’s ambition to halve the stillbirth rate by 2025 has not been met^2,3^. Marked variation in stillbirth rates between and within high-income countries, such as that demonstrated here, reflects the influence of broader public health determinants that extend beyond the individual clinical risk factors which form the basis of risk assessment in maternity care^26^. Socioeconomic deprivation, maternal ethnicity, migration status, intimate partner violence, obesity, smoking, advanced maternal age and pre-existing medical conditions are consistently associated with increased stillbirth risk, mirroring patterns of social and health disadvantage across populations^3,4,6,27,28^.

Furthermore, inequalities in access to and uptake of high-quality antenatal care contribute substantially to disparities in stillbirth risk^26,28^. Thus, a significant proportion of stillbirths are considered potentially preventable by optimisation of preconception health, smoking cessation and equitable implementation of evidence-based maternity care such as continuity of carer and access to ultrasound scanning. Interventions such as the Saving Babies’ Lives Care Bundle have been rolled out in an attempt to reduce stillbirth rates^29^. Whilst this has been partially successful, it addresses only one of the determinants of stillbirth investigated here (cigarette smoking)^30^. Some factors require investment in population health, for example interventions to counteract obesity or to address the impact of socioeconomic deprivation.

Recently, the quality of maternity services has faced significant scrutiny due to a focus on preventable adverse outcomes, including stillbirth^31,32^. However, our study suggests that maternity care is not the sole determinant of pregnancy outcome. It identifies crucial aspects of population health which also need to be addressed if inequity in stillbirth and perinatal death is to be reduced in line with the ambitions outlined in the 2016 Lancet Ending Preventable Stillbirths Series^33^. The unequal distribution of population risk factors needs to be met with a proportionate distribution of resources to address the risk factors prevalent in each locality. For example, localities with the highest rates of cigarette smoking require proportional resources to reduce smoking before and during pregnancy. The geographical distribution shown in our analysis also highlights LADs which may be overlooked in terms of stillbirth risk, most notably areas of coastal deprivation.

Some risk factors require further exploration and the co-development of interventions with members of affected populations. The district characteristic most clearly associated with risk in this analysis was the South Asian population share. Although this is consistent with national perinatal mortality surveillance, we were not able to explore why this disparity exists. It is probable that this association does not reflect a single causal link but various aspects of maternity care provision, health literacy and health-seeking behaviour, as well as cultural factors such as higher rates of consanguineous marriage in certain populations^34^. Thus, deeper exploration is required at the local level to identify which populations are most affected and to understand why. For example, initiatives to address health literacy and access to care have met with varied success, which may be in part due to inadequate community engagement during intervention development. In Manchester, one of the areas highlighted as having a high probability of exceeding the England rate, health literacy and access to care were identified as an issue, and a co-designed digital animation in Arabic, English and Urdu was associated with an increase in mothers’ knowledge about stillbirth and its associated factors^35^. In Leicester, the JanamApp provides evidence-based information in English and six South Asian languages to reduce the language barriers experienced by service users whose first language is not English^36^.

## Conclusions

Model-based approaches, such as the one presented here based on generalised linear mixed models, provide a statistically rigorous approach to make the best use of routinely published national data to better understand stillbirth risk across local authority districts in England. One of their main advantages is their ability to handle data that are incomplete or available at different spatial units, while quantifying how confidently each district can be classified. In this study we found that LAD characteristics, in particular the South Asian population share and deprivation, explained most of the variation between districts. Exceedance probabilities identified a small number of districts, concentrated in the West Midlands, London and the East Midlands, where elevated risk is very likely above the England rate. They could help guide local decision-making on where to prioritise prevention, and, in districts where the evidence remains inconclusive, on where further data collection may be needed to support decisions.

## Supporting information

Detailed description of data and methods

Detailed results

## Acknowledgments

During the preparation of this manuscript, the authors used Claude (Anthropic) to assist with writing and debugging analysis code in R, producing figures, drafting and improving some of the text. The research question, study design, selection of data sources, statistical methodology, model specification, and the interpretation of the results were conceived and determined entirely by the authors. Any AI-assisted output was critically reviewed, verified and revised by the authors, who take full responsibility for the content of the publication.

## Funding

None to declare.

## Conflict of interest

None to declare.

## Data availability

All data analysed are publicly available aggregate statistics; the harmonised dataset and code are available in the R package *stillbirthmap* (https://github.com/giorgistat/stillbirths-mapping).

## Notes

### Competing Interest Statement

The authors have declared no competing interest.

### Author Declarations

Office for National Statistics (ONS), Births in England and Wales: birth registrations, 2024 and 2025 editions: https://www.ons.gov.uk/peoplepopulationandcommunity/birthsdeathsandmarriages/livebirths/datasets/birthsinenglandandwalesbirthregistrations Ministry of Housing, Communities and Local Government, English Indices of Deprivation 2025: https://www.gov.uk/government/statistics/english-indices-of-deprivation-2025 ONS, Census 2021, Ethnic group (detailed) (TS022), Lower Tier Local Authorities: https://www.ons.gov.uk/datasets/TS022/editions/2021/versions/1 Office for Health Improvement and Disparities (OHID), Fingertips Public Health Profiles, indicators 92250, 93085, 93881 and 94131: https://fingertips.phe.org.uk/ ONS Open Geography Portal, Local Authority Districts (May 2024) Boundaries UK BGC: https://geoportal.statistics.gov.uk/

