## Supplementary material for "Mapping stillbirth risk across local authorities in England by integrating multiple national data sources": Detailed description of data and methods

This document contains six sections. Section S1 describes the data sources and their harmonisation (Table S1, Figure S1). Section S2 gives the main stillbirth model and Section S3 the joint model for obesity in early pregnancy (Table S2, Figure S2). Section S4 checks for residual spatial correlation (Table S3). Section S5 describes the cross-validation, scoring rules and posterior predictive checks and reports their results (Table S4, Figures S3 and S4). Section S6 reports the sensitivity analyses (Table S5).

The posterior summaries for all 294 local authority districts are provided separately as Supplementary Data (Excel workbook).

#### S1. Data sources and harmonisation

##### S1.1 Sources

Table S1 lists every input, its publisher, period and the geography at which it is published.

**Table S1. Data sources.**

| Variable | Source | Identifier | Period | Published geography |
| --- | --- | --- | --- | --- |
| Live births and stillbirths by mother’s usual residence | ONS, Births in England and Wales: birth registrations | 2024 edition, Table 2 | Calendar year 2024 | LAD (2024) |
| Deprivation | MHCLG, English Indices of Deprivation 2025, IMD | File 1, IMD25 | 2025 release | LSOA (2021), n = 33,755 |
| % Black, % South Asian | ONS Census 2021 | TS022, detailed ethnic group | 21 March 2021 | LAD (2021) |
| % deliveries to women aged 35+ | OHID Fingertips | 92250 | 2024/25 | LAD (from April 2023) |

| Variable | Source | Identifier | Period | Published geography |
| --- | --- | --- | --- | --- |
| % smoking at time of delivery | OHID Fingertips | 93085 | 2024/25 | Sub-ICB, displayed by LAD |
| Adult obesity prevalence (sensitivity analyses; obesity sub-model) | OHID Fingertips (Active Lives Survey) | 93881 | 2024/25 | LAD (from April 2023) |
| % obese at booking (BMI $\geq 30$ kg/$m^2$) | OHID Fingertips (Maternity Services Data Set) | 94131 | 2022/23 and 2023/24 | Upper-tier LA (from April 2023) |
| Boundaries | ONS Open Geography Portal | LAD May 2024 UK BGC | May 2024 | LAD |
| LAD to upper-tier lookup | OHID Fingertips area hierarchy | parent area type 502 | 2024 | LAD → upper-tier LA |

#### S1.2 Analysis units

The 296 English LADs of May 2024 were reduced to N = 294 units by merging the Isles of Scilly (E06000053) into Cornwall (E06000052) and the City of London (E09000001) into Hackney (E09000012).

Both pairs are published jointly in at least one source. Counts were summed; Fingertips proportions were recomputed from counts where available and otherwise taken from the larger authority.

Two code changes were reconciled: ONS 2024 births use the new codes for Barnsley (E08000038) and Sheffield (E08000039), which were recoded to E08000016 and E08000019 to match the other sources. Census 2021 ethnicity counts for districts reorganised in April 2023 (Cumberland, Westmorland and Furness, North Yorkshire and Somerset) were aggregated from their predecessor districts.

#### S1.3 Variable definitions

The stillbirth rate is the number of stillbirths (babies born after 24 or more completed weeks of pregnancy without signs of life) per 1,000 total births, where total births $b_i$ are live births plus stillbirths. In 2024 England recorded 567,708 live births and 2,182 stillbirths (rate 3.829 per 1,000).

Deprivation was derived from the Index of Multiple Deprivation. For LSOA $l$ with national IMD rank $r_l$ (1 = most deprived) among $L$ = 33,755 LSOAs, the deprivation percentile is 100 ×

$[1 - (r_l - 0.5)/L]$. The LAD value is the unweighted mean over its LSOAs, on a 0–100 scale where higher means more deprived.

The percentage of Black residents includes all “Black, Black British, Black Welsh, Caribbean or African” categories of the Census 2021, and the percentage of South Asian residents includes the detailed Asian categories Indian, Pakistani, Bangladeshi, Sri Lankan, Kashmiri, Punjabi, Sikh, Tamil, Nepali, Gujarati, Goan and Bengali. Both use the total usual resident population as denominator.

The maternal age indicator is the number of deliveries to women aged 35 or over divided by all deliveries with known maternal age. Torbay was suppressed for 2024/25, so its most recent published value (2021/22) was used.

Smoking at the time of delivery is published by NHS sub-Integrated Care Board location. Fingertips displays the sub-ICB value for every LAD it contains, so LADs in the same sub-ICB share a value.

Fingertips flags 50 LADs for data-quality concerns in the maternal age or smoking indicators. These were retained in the main analysis and excluded in a sensitivity analysis.

For obesity in early pregnancy, upper-tier values were available for 99 of the 151 upper-tier authorities covering the 294 LADs: 75 values for 2022/23 and 90 for 2023/24, 165 observations in total. These authorities contain 181 LADs. Each published value is the percentage of booking appointments with BMI $\geq 30$ kg/m$^2$, with the number of bookings, which gives its binomial standard error.

Figure S1 maps all covariates.

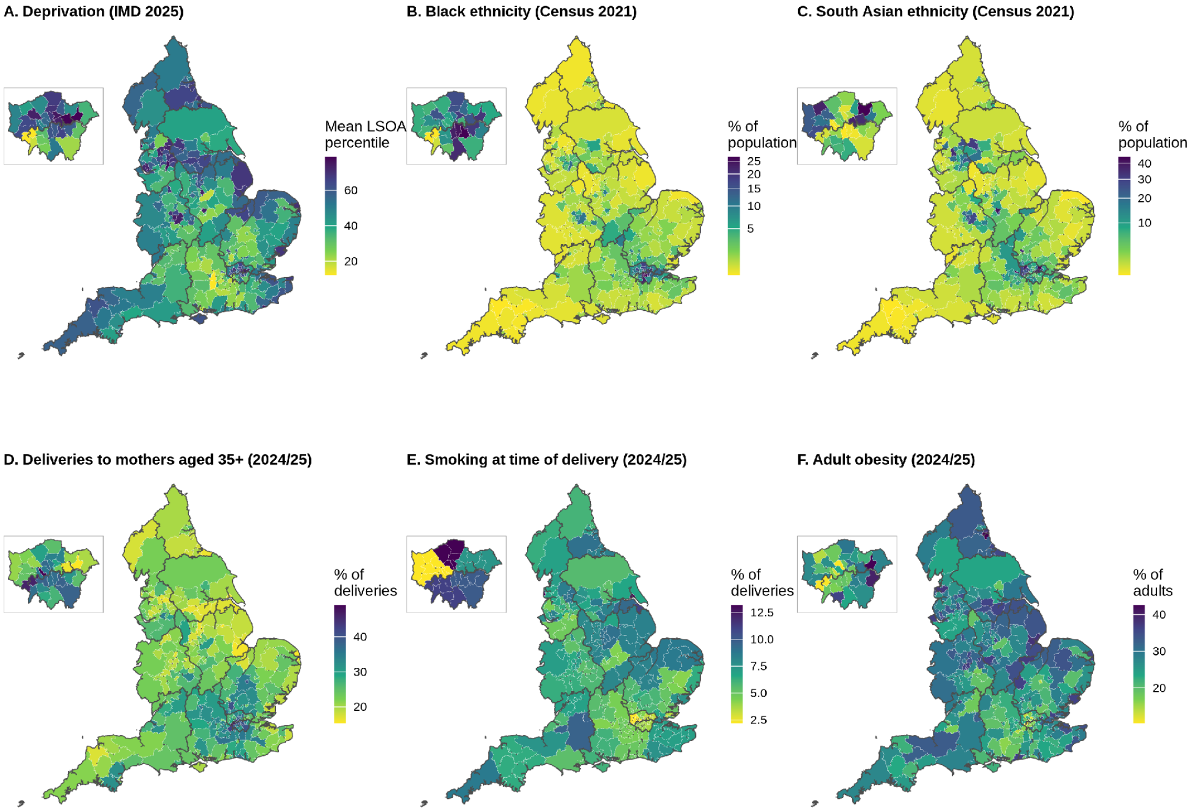


*Figure S1. Covariates used in the stillbirth model and in the obesity sub-model, by local authority district (inset: London; region boundaries outlined). Ethnicity panels use a square-root colour scale. Darker colours indicate higher values.*

#### S1.4 Neighbourhood structure

LADs $i$ and $j$ are neighbours ($a_{ij} = 1$) if their boundaries share at least one point (queen contiguity), computed on the full-resolution boundaries. The Isle of Wight was linked to Portsmouth, Southampton and New Forest. The resulting graph is connected, with 750 edges (mean 5.102 neighbours). It is used only to test for residual spatial correlation (Section S4).

### S2. Main stillbirth model

Let $Y_i$ be the number of stillbirths, with observed value $y_i$, and $b_i$ the known number of total births in LAD $i = 1, \ldots, N$ ($N = 294$). Let $x_{ik}$, $k = 1, \ldots, 5$, be deprivation, % Black, % South Asian, % mothers aged 35+ and % smoking, and let $O_i$ be the (latent) percentage of women obese at booking. Throughout, upper-case Latin letters denote random variables, lower-case Greek letters denote parameters, and lower-case Latin letters denote known quantities. The main model is a Poisson generalised linear mixed model. Conditionally on the LAD random effect $Z_i$,

$$Y_i | Z_i \sim Poisson\left(b_i \lambda_i\right),$$

$$log\lambda_i = \beta_0 + \sum_{k=1}^{5} \beta_k \tilde{x}_{ik} + \beta_{ob} \tilde{O}_i + Z_i, \qquad Z_i \sim^{iid} N\left(0, \sigma^2\right),$$

where $\lambda_i$ is the stillbirth rate per total birth, a function of $Z_i$ and $O_i$. Covariates are standardised, $\tilde{x}_{ik} = \left(x_{ik} - x^{-}_{k}\right)/s_k$, with the LAD mean and standard deviation. Obesity is standardised with the mean and SD of the published upper-tier values, $\tilde{O}_i = \left(O_i - c\right)/s$, where $c$ = 26.000 and $s$ = 5.197 percentage points.

Integrating over $Z_i$ gives a Poisson–lognormal marginal distribution for $Y_i$, with $Var\left(Y_i\right) = E\left(Y_i\right) + E\left(Y_i\right)^2 \{exp\left(\sigma^2\right) - 1\}$, which accommodates overdispersion relative to the Poisson. The random effect is non-centred, $Z_i = \sigma Z_i^*$ with $Z_i^* \sim N(0, 1)$, for efficient sampling.

The prior distributions are

$$\beta_0 \sim N\left(-5.5, 2^2\right), \qquad \beta_k, \beta_{ob} \sim N\left(0, 0.5^2\right), \qquad \sigma \sim N^+(0, 1).$$

The prior on $\beta_0$ is centred near the log of a typical stillbirth rate (exp(−5.5) ≈ 4.1 per 1,000). The prior on each $\beta_k$ puts 95% of its mass on rate ratios between 0.38 and 2.7 per standard deviation. $N^+$ denotes the half-normal distribution. In the sensitivity analysis the scale of the prior on $\sigma$ was increased from 1 to 2.5.

The rate ratio for an increase of $\Delta$ units in covariate $k$ is

$$RR_k(\Delta) = exp\left(\beta_k \Delta / s_k\right),$$

with $\Delta$ = 10 percentile points for deprivation, 5 pp for ethnicity, maternal age and obesity, and 2 pp for smoking. For obesity $s_k$ is replaced by $s$ = 5.197. The posterior probability $P(RR > 1 \mid \mathbf{y})$ is reported alongside each RR.

The quantity mapped is the posterior distribution of $\lambda_i$, reported per 1,000 total births. The relative rate against England is $\lambda_i / r_E$, with $r_E$ = 3.829 per 1,000.

All models were fitted with four chains of 1,000 warm-up and 1,000 sampling iterations, giving 4,000 posterior draws. Across all main-model parameters the maximum R-hat was 1.003 and the minimum bulk effective sample size was 1,038 (Table S2). There were no divergent transitions.

### S3. Joint model for obesity in early pregnancy

#### S3.1 Latent LAD values

Each LAD’s percentage of women obese at booking, $O_i$, is unknown. It is modelled as

$$O_i = \alpha_0 + \sum_{p=1}^{6} \gamma_p \tilde{w}_{ip} + \tau U_{g(i)}, \qquad U_g \sim^{iid} N(0, 1),$$

where $g(i)$ is the upper-tier authority containing LAD $i$ (G = 151), and $\tilde{w}_{ip}$ are the standardised values of adult obesity, % mothers aged 35+, deprivation, % Black, % South Asian and % smoking. The upper-tier effect $\tau U_g$ lets LADs in the same county share unexplained variation. Different covariate values let them differ within a county.

#### S3.2 Observation model

Let $m$ = 1, …, M (M = 165) index published values $Q_m$, each for an upper-tier authority $g_m$ and a period, 2022/23 or 2023/24, with $e_m = 1$ if the period is 2022/23 and 0 otherwise. A published value is a births-weighted average of the LAD values it contains, plus sampling error:

$$Q_m | O \sim N\left( \sum_{i:\, g(i)=g_m} h_{mi} O_i + \delta e_m, \; s_m^2 + \omega^2 \right), \qquad h_{mi} = \frac{b_i}{\sum_{j:\, g(j)=g_m} b_j}.$$

Here $s_m = 100\sqrt{\hat{p}_m \left(1 - \hat{p}_m\right)/n_m}$ is the binomial standard error, with $\hat{p}_m = q_m/100$, $q_m$ the observed value of $Q_m$ and $n_m$ the number of bookings; $\delta$ is the shift between 2022/23 and 2023/24, so that $O_i$ refers to 2023/24; and $\omega$ is additional error not explained by binomial sampling, for example from incomplete recording of BMI.

Upper-tier authorities with no published value contribute no observations. Their LADs’ $O_i$ are still estimated from the covariates and from the stillbirth data through $\beta_{ob}$.

The prior distributions for this component are $\alpha_0 \sim N(26, 10^2)$, $\gamma_p \sim N(0, 5^2)$, $\tau \sim N^+(0, 5^2)$, $\delta \sim N(0, 2^2)$ and $\omega \sim N^+(0, 2^2)$.

#### S3.3 Joint estimation

The joint posterior is

$$p\left(\beta, \sigma, Z, O, \alpha_0, \gamma, \tau, U, \delta, \omega | y, q\right) \propto \prod_{i=1}^{N} Pois\left(y_i | b_i \lambda_i\right) \prod_{m=1}^{M} N\left(q_m | \cdot\right) \times priors,$$

with $\lambda_i$ depending on $O_i$ through $\beta_{ob}$. The two parts are fitted together in one Stan program[1], so posterior draws of $\beta_{ob}$, $\lambda_i$ and the exceedance probabilities integrate over uncertainty in $O_i$. The stillbirth counts also inform $O_i$, through $\beta_{ob}$. With 2,182 stillbirths spread over 294 LADs this feedback is weak, and the latent values are driven mainly by the published values and covariates (Figure S2). A “cut” model, which blocks this feedback, was not used.

Table S2 gives posterior summaries of all parameters of the joint model, and Figure S2 compares the published upper-tier values with the latent LAD estimates.

**Table S2. Posterior summaries of the main (joint) model parameters.** $\beta$ coefficients are per standard deviation of the covariate (log scale). $\gamma$ coefficients are in percentage points of obesity in pregnancy per standard deviation of the covariate.

| Parameter | Median | 95% CrI | R-hat | Bulk ESS |
|---|---|---|---|---|
| $\beta_0$ (intercept, log rate per birth) | −5.651 | −5.708, −5.597 | 1.001 | 4358 |
| $\beta_1$ deprivation (IMD 2025) | 0.053 | −0.023, 0.123 | 1.000 | 6574 |
| $\beta_2$ % Black | 0.037 | −0.025, 0.100 | 1.000 | 4284 |
| $\beta_3$ % South Asian | 0.077 | 0.020, 0.135 | 1.001 | 3514 |
| $\beta_4$ % deliveries to mothers 35+ | 0.045 | −0.119, 0.215 | 1.000 | 2689 |
| $\beta_5$ % smoking at delivery | 0.004 | −0.066, 0.071 | 1.001 | 6487 |
| β_ob obesity in early pregnancy (latent) | 0.116 | −0.066, 0.298 | 1.001 | 2705 |
| $\sigma$ (SD of LAD effects) | 0.074 | 0.004, 0.175 | 1.003 | 1038 |
| $a_0$ (obesity intercept, %) | 26.736 | 26.360, 27.099 | 0.999 | 2382 |
| $\gamma_1$ adult obesity | 1.259 | 0.716, 1.803 | 1.001 | 2283 |
| $\gamma_2$ % mothers 35+ | −3.408 | −4.075, −2.711 | 1.003 | 2046 |

| Parameter | Median | 95% CrI | R-hat | Bulk ESS |
|---|---|---|---|---|
| $\gamma_3$ deprivation | −0.308 | −0.828, 0.224 | 1.000 | 2450 |
| $\gamma_4$ % Black | 0.503 | 0.106, 0.899 | 1.000 | 2042 |
| $\gamma_5$ % South Asian | −0.842 | −1.179, −0.495 | 1.002 | 2626 |
| $\gamma_6$ % smoking | 0.230 | −0.262, 0.704 | 1.000 | 2485 |
| $\tau$ (SD of upper-tier effects, pp) | 1.443 | 1.186, 1.736 | 1.001 | 1333 |
| $\delta$ (2022/23 period offset, pp) | −0.701 | −0.999, −0.391 | 1.000 | 8530 |
| $\omega$ (extra observation error, pp) | 0.412 | 0.039, 0.723 | 1.001 | 1094 |

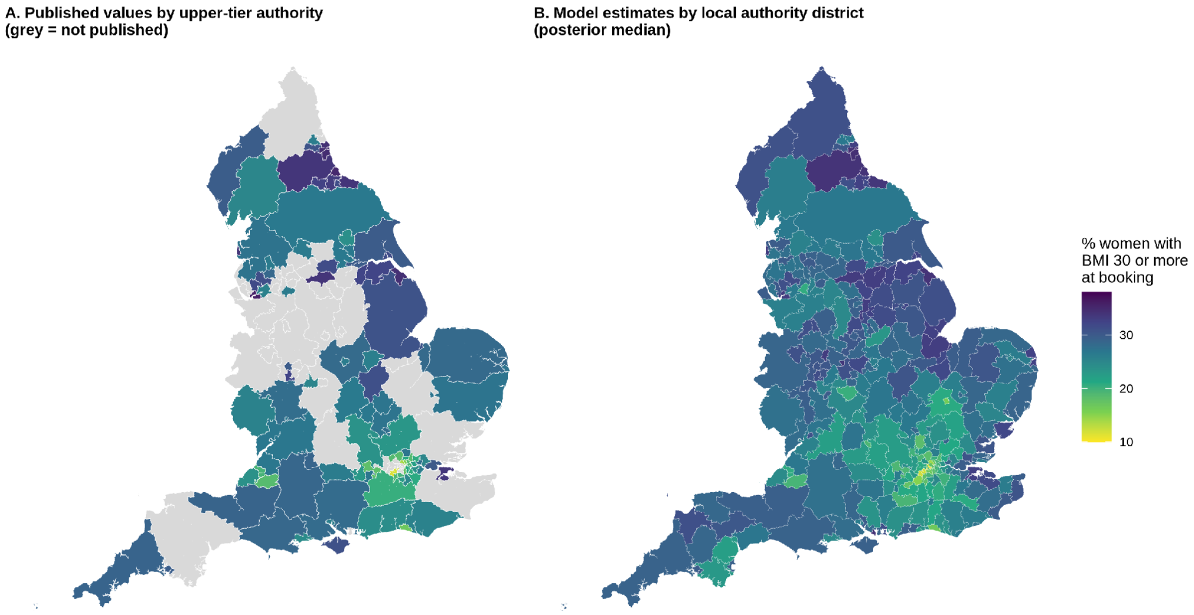



*Figure S2. Obesity in early pregnancy (% of women with body mass index ≥ 30 $kg/m^2$ at the booking appointment). (A) Values as published by OHID, one value per upper-tier authority (county or unitary authority), for 2023/24, or 2022/23 where 2023/24 is unavailable; grey, not published. These are the data entering the measurement model. (B) Latent LAD values estimated by the joint model (posterior median). Colour scale: viridis (colour-blind safe).*

### S4. Residual spatial correlation

The main model assumes that the LAD random effects $Z_i$ are independent. We checked this assumption on the residuals of the fitted model. Let $\hat{\mu}_i = S^{-1} \sum_s b_i \lambda_i^{(s)}$ be the posterior mean of the expected count and $r_i = \left(y_i - \hat{\mu}_i\right)/\sqrt{\hat{\mu}_i}$ the Pearson residual. With row-standardised neighbourhood weights $a_{ij}$ (Section S1.4), Moran’s I is

$$I = \frac{\sum_i \sum_j a_{ij}\left(r_i - r^{-}\right)\left(r_j - r^{-}\right)}{\sum_i \left(r_i - r^{-}\right)^2},$$

whose expected value under no spatial correlation is $-1/(N-1) = -0.003$. The observed value was compared with the 95% range of its distribution under 9,999 random permutations of the residuals across LADs. To look beyond immediate neighbours, the statistic was also computed for second- and third-order neighbours (neighbours of neighbours, and so on), giving a spatial correlogram. Finally, as a posterior predictive check that accounts for uncertainty in the fitted values, for 1,000 posterior draws *s* we compared $I$ computed from the observed residuals $\left(y_i - \mu_i^{(s)}\right)/\sqrt{\mu_i^{(s)}}$ with $I$ computed from residuals of replicate counts $Y_i^{rep} \sim Poisson\left(\mu_i^{(s)}\right)$, and report the median and 95% interval of the difference between the replicate and observed statistics across draws; an interval that includes zero indicates no more spatial correlation than expected under the model.

Results are given in Table S3. In the main model, Moran's I of the residuals for immediate neighbours was −0.011 (permutation range −0.077, 0.076), and all checks, including those for second- and third-order neighbours and the posterior predictive comparison, were consistent with no residual spatial clustering, supporting the use of independent random effects. By comparison, in the model without covariates Moran's I for immediate neighbours (0.071) lay at the upper limit of its permutation range (−0.077, 0.074), indicating weak clustering of stillbirth rates that the covariates account for. Hence, all checks were consistent with no residual spatial correlation, supporting independent random effects as defined in the model fitted to the data.

**Table S3. Residual spatial correlation.** Moran’s I of Pearson residuals for neighbours of order 1 to 3, with the 95% range of the statistic under random permutation of the residuals (values expected with no spatial correlation); and the posterior predictive comparison of Moran’s I for observed and replicate residuals, given as the median and 95% interval of the difference (replicate minus observed).

| Model | Moran’s I, order 1 (permutation range) | Order 2 | Order 3 | Replicate minus observed I (95% interval) |
| --- | --- | --- | --- | --- |
| Main model (six covariates) | −0.011 (−0.077, 0.076) | −0.030 (−0.052, 0.047) | 0.000 (−0.042, 0.038) | −0.001 (−0.082, 0.083) |
| No covariates | 0.071 (−0.077, 0.074) | −0.014 (−0.052, 0.049) | 0.004 (−0.042, 0.037) | −0.064 (−0.149, 0.027) |

### S5. Cross-validation and scoring rules

#### S5.1 Folds

The 294 LADs were sorted by total births and split into consecutive blocks of ten. Within each block, LADs were randomly assigned to folds 1–10 (seed 20251116). Each fold therefore contains LADs across the full range of sizes.

For fold $f$, the counts $y_i$, $i \in F_f$, were removed from the likelihood. The model was refitted on the remaining LADs (four chains, 500 warm-up and 500 sampling iterations). Draws $\lambda_i^{(s)}$, $s = 1, \ldots, S$ (S = 2,000), were obtained for the held-out LADs. Held-out LADs keep their covariates. Because a held-out LAD contributes no likelihood term for its count, its random effect is drawn from its population distribution, $Z_i^{(s)} = \sigma^{(s)} Z_i^{*(s)}$ with $Z_i^{*(s)} \sim N(0, 1)$, so its predictive distribution reflects its covariates and the between-LAD variance only. For the joint model their upper-tier obesity values remain in the obesity observation model, because these are known covariate information rather than outcomes.

#### S5.2 Scores

Both scores are strictly proper scoring rules for count data[5,6]. For the logarithmic score, the predictive density of a held-out count is estimated by

$$\hat{p}\left(y_i | y_{-f}\right) = \frac{1}{S} \sum_{s=1}^{S} Pois\left(y_i | b_i \lambda_i^{(s)}\right), \qquad ELPD = \sum_{i=1}^{N} log \hat{p}\left(y_i | y_{-f(i)}\right).$$

The ranked probability score is defined from the predictive CDF $\hat{F}_i(k) = S^{-1} \sum_s P\left(Y \leq k | b_i \lambda_i^{(s)}\right)$ as

$$RPS_i = \sum_{k=0}^{\infty} \left(\hat{F}_i(k) - 1\left[y_i \leq k\right]\right)^2,$$

truncated where the predictive mass beyond *k* is negligible. We report the percentage change in mean RPS relative to the reference model.

Two models A and B were compared through the LAD-level differences in log score, $d_i = log\hat{p}_A(y_i) - log\hat{p}_B(y_i)$, giving

$$\Delta ELPD = \sum_i d_i, \qquad SE(\Delta ELPD) = \sqrt{N\,\hat{Var}(d_i)}.$$

In the drop-one-covariate analysis, for each covariate *k* the main model was refitted without it on the same folds. The ELPD loss is ΔELPD₋□ = ELPD(main) − ELPD(main without *k*); larger values mean more predictive information unique to that covariate. For obesity in pregnancy, dropping it removes $\beta_{ob}$, so the obesity sub-model no longer affects the stillbirth predictions. These comparisons were descriptive. All covariates were kept in the main model.

The posterior predictive checks in Figure S3 are motivated as follows. Comparing the observed rate $1000\,y_i/b_i$ with a point prediction such as $1000\,\lambda^{-}_i$ is not a like-for-like comparison, because the observed rate contains Poisson sampling variation that the predicted rate does not. We therefore compared the observed data with replicate data drawn from the cross-validated posterior predictive distribution. For each held-out LAD *i* and each posterior draw *s* from the fit that excluded its fold, we simulated

$$Y_i^{rep(s)} \sim Poisson\left(b_i \lambda_i^{(s)}\right), \qquad s = 1, ..., S,$$

so that the replicates combine uncertainty about $\lambda_i$ with Poisson variation. Three checks were made. First, for each LAD we computed the 5% and 95% quantiles of $1000\,Y_i^{rep(s)}/b_i$ and recorded whether the observed rate lay within this 90% predictive interval. Second, LADs were grouped into tenths $G_1, ..., G_{10}$ of their predictive mean rate, and for each group the replicate pooled rate $1000 \sum_{i \in G_k} Y_i^{rep(s)} / \sum_{i \in G_k} b_i$ was computed for every draw; its 2.5% and 97.5% quantiles give a 95% predictive interval against which the observed pooled rate is compared. Because the replicates for a group are summed within each draw, these intervals correctly account for both the shared parameter uncertainty and the Poisson variation of the group total. Third, for count data the probability integral transform is not continuous, so we used the randomised PIT[6],

$$T_i = \hat{F}_i(y_i - 1) + V_i\left[\hat{F}_i(y_i) - \hat{F}_i(y_i - 1)\right], \qquad V_i \sim Uniform(0, 1),$$

where $\hat{F}_i$ is the predictive CDF defined above. If the predictions are calibrated, the $T_i$ are uniformly distributed on (0, 1).

#### S5.3 Results

Compared with a model without covariates, the main model increased the ELPD by 15.262 (SE 6.209) and reduced the RPS by 8.2% (Table S4). Deprivation alone increased the ELPD by 11.914 (SE 4.974), and the further improvement of the main model over deprivation alone, 3.348 (SE 3.819), was within sampling error. Using obesity in pregnancy rather than adult obesity improved the ELPD by 1.438 (SE 0.934). When covariates were removed one at a time, the largest loss occurred for the South Asian population share (ELPD loss 3.164, SE 2.423); the losses for the other covariates were small, indicating that their predictive information overlaps because they share similar geographical patterns (Table S4).

**Table S4. Predictive performance in ten-fold cross-validation: model comparisons and drop-one-covariate analysis.**

| Comparison | ΔELPD (SE) | Change in RPS |
| --- | --- | --- |
| *Models compared with a model without covariates* | | |
| Main model (six covariates, joint obesity) | 15.262 (6.209) | −8.2% |
| Adult obesity in place of obesity in pregnancy | 13.825 (6.061) | −7.3% |
| Deprivation only | 11.914 (4.974) | −5.7% |
| *Loss when one covariate is removed from the main model* | | |
| South Asian ethnicity | 3.164 (2.423) | +2.3% |
| Deprivation | 0.527 (1.429) | −0.1% |
| Black ethnicity | 0.499 (1.250) | +0.3% |
| Obesity in early pregnancy | 0.374 (1.183) | +0.5% |
| Deliveries to mothers aged 35+ | −0.514 (0.598) | −0.1% |
| Smoking at time of delivery | −0.609 (0.272) | −0.2% |

ELPD, expected log predictive density (higher is better); RPS, ranked probability score (lower is better); SE, standard error. Cross-validation is used descriptively, and all covariates are retained in the main model.

Figure S3 compares the observed rates with the cross-validated predictions, with predictive intervals that include Poisson sampling variation. For individual LADs, 272 of the 294 observed rates (92.5%) lay within their 90% predictive intervals. When LADs were grouped into tenths of predicted rate, the observed rates rose from 2.613 per 1,000 in the group with the lowest predictions to 4.596 per 1,000 in the group with the highest, and every group’s observed rate lay within its 95% predictive interval. The randomised PIT values were close to uniform (Figure S4).

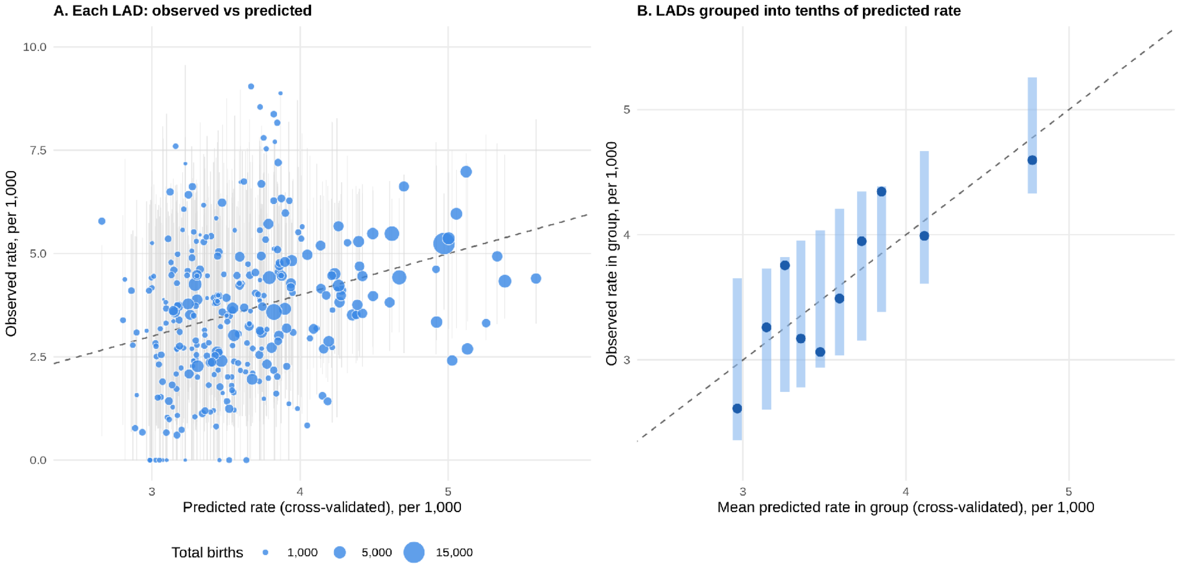


*Figure S3. Cross-validated predictions against observed stillbirth rates for the main model (ten-fold cross-validation). Predictive intervals were obtained by simulating replicate stillbirth counts from a Poisson distribution for each posterior draw of the predicted rate, so they include Poisson sampling variation. (A) Observed rate in each LAD against its predicted rate, with the 90% predictive interval (grey bars); point size is proportional to total births. (B) LADs grouped into tenths of predicted rate: observed pooled rate (points) and 95% predictive interval of the pooled rate (bars) against the mean predicted rate. The dashed line indicates perfect agreement.*

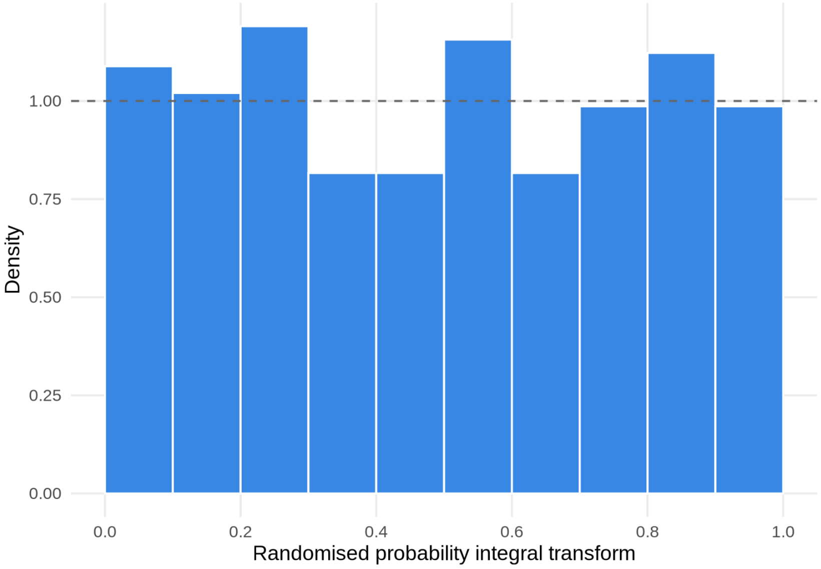


*Figure S4. Histogram of randomised probability integral transform (PIT) values of the observed stillbirth counts under the cross-validated predictive distribution of the main model. A flat histogram (dashed line at density 1) indicates calibrated predictions.*

### S6. Sensitivity analyses

The main model was refitted with (i) a wider half-normal prior on $\sigma$ (scale 2.5 instead of 1); (ii) the 50 LADs with Fingertips data-quality flags excluded; and (iii) adult obesity in place of the latent obesity in pregnancy. A deprivation-only model is shown for reference. Rate ratios are compared in Table S5. The South Asian rate ratio ranged from 1.036 to 1.047 across all models.

**Table S5. Rate ratios (posterior median and 95% CrI) across models.** IMD, Index of Multiple Deprivation; Age 35+, deliveries to mothers aged 35 or over; pp, percentage points. †Obesity in early pregnancy (latent, joint model) in the main model and its sensitivity analyses; adult obesity in the adult-obesity models.

| Model | IMD (10 pts) | Black (5 pp) | S. Asian (5 pp) | Age 35+ (5 pp) | Smoking (2 pp) | Obesity (5 pp)† |
| --- | --- | --- | --- | --- | --- | --- |
| Main (joint, IID) | 1.036 (0.985, 1.085) | 1.041 (0.973, 1.115) | 1.047 (1.012, 1.084) | 1.036 (0.911, 1.183) | 1.005 (0.931, 1.080) | 1.119 (0.939, 1.332) |
| Wider prior on $\sigma$ | 1.034 (0.986, 1.086) | 1.043 (0.974, 1.117) | 1.047 (1.012, 1.084) | 1.035 (0.909, 1.183) | 1.003 (0.932, 1.081) | 1.117 (0.940, 1.344) |
| Excluding 50 flagged LADs | 1.040 (0.984, 1.101) | 1.060 (0.984, 1.150) | 1.037 (0.997, 1.078) | 1.020 (0.879, 1.177) | 1.006 (0.921, 1.091) | 1.120 (0.923, 1.357) |
| Adult obesity, IID | 1.029 (0.981, 1.080) | 1.056 (0.992, 1.122) | 1.036 (1.009, 1.065) | 0.979 (0.914, 1.053) | 1.010 (0.943, 1.081) | 1.027 (0.964, 1.093) |
| Deprivation only | 1.088 (1.053, 1.123) | – | – | – | – | – |
